# Concordance Between Self-Reported and Electronic Health Record-Documented Smoking History for Lung Cancer Screening Eligibility

**DOI:** 10.64898/2026.12.15.26370578

**Authors:** Kanishk Satish, Thue Rammaha, Patricia Salyer, Albina Hashmi, Christopher Jung, Ali Lateef, Audrey Aton, Nina Smock, Benjamin L. Hoemann, Michelle I. Silver, Li-Shiun Chen, Alex T. Ramsey

## Abstract

**Introduction:** To evaluate concordance between self-reported and electronic health record (EHR)-documented pack-year smoking history among adults assessed for lung cancer screening (LCS) eligibility, and whether concordance varied by subgroup.

**Methods:** We conducted a cross-sectional analysis of adults aged 50–80 in a primary care-based pragmatic clinical trial. Self-reported pack-years came from telephone screening; EHR pack-years were abstracted from structured fields and notes. Concordance was assessed using Spearman correlation, Bland–Altman, Cohen’s kappa, and McNemar’s test at the 20 pack-year threshold. Subgroups included age, gender, and race. Multivariable logistic regression evaluated race as a predictor of discordant eligibility.

**Results:** Of 997 adults, 753 (75.5%) had self-reported and EHR pack-year data. Median age was 61 years; 50.5% were Black, 48.2% White, and 58.6% female. Pack-year eligibility agreement was moderate in continuous and binary analyses (Spearman=0.63; Cohen’s kappa=0.46), with 27.2% differentially classified across data sources. Concordance varied by race, with kappa 0.28 among Black participants versus 0.63 among White participants. Black participants had higher adjusted odds of discordant eligibility (aOR 2.34, 95% CI 1.65 to 3.31). EHR completeness did not differ by race (aOR 0.77, 95% CI 0.56 to 1.05).

**Conclusions:** Pack-year eligibility classification differed substantially by data source, and discordance was greater among Black participants, indicating a concordance disparity distinct from previous eligibility-criterion disparities. Understanding data source discordance and eligibility-criterion disparities is important for ensuring accurate data are available to identify all who could benefit from LCS. Workflows combining structured self-report with EHR documentation should be evaluated as a mitigation strategy.

## Introduction

Lung cancer is the leading cause of cancer-related mortality in the United States, with an estimated 125,070 deaths in 2024.[1,2] Low-dose computed tomography (LDCT) reduces lung cancer mortality in adults at elevated risk.[3,4] In 2021, the U.S. Preventive Services Task Force (USPSTF) updated its recommendations to support annual LDCT screening for adults aged 50 to 80 years with at least a 20 pack-year smoking history who currently smoke or quit within the past 15 years.[5] In 2023, the American Cancer Society broadened eligibility by removing years since quitting as a criterion.[6] Across both guidelines, a ≥20 pack-year smoking history remains the shared exposure-based threshold for screening eligibility.

Ascertainment of pack-year history is therefore a clinically important task because screening eligibility depends on accurate documentation of cumulative tobacco exposure. Misclassification across the 20 pack-year threshold has direct implications for determining screening eligibility. Underestimation may exclude adults at elevated risk from LDCT screening, while overestimation may expose patients to radiation, false-positive results, and invasive follow-up procedures.[7] Despite guideline recommendations, LDCT screening uptake remains low nationally, with only 16.4% to 18.1% of eligible adults screened in 2022.[8,9] Primary care clinicians play a central role in identifying and referring eligible patients for screening, yet one academic-center study found only 12.3% reported ordering LDCT for screening.[10]

Self-report and electronic health record (EHR) documentation are the most common methods used to identify eligible patients for LDCT screening, but each contains practical limitations. Self-report in research settings is susceptible to recall and social desirability biases and difficulty with reconstructing variable smoking intensity over decades.[11] EHR documentation in clinical practice is frequently incomplete, with missing granular components (years smoked, packs per day, age at quit) required to compute total pack-years.[12] Leading EHR systems compound this by calculating pack-years from only the most recently recorded entry, which can underestimate cumulative exposure.[13] Because EHR-derived smoking history is increasingly used to identify patients for lung cancer screening, evaluating concordance between structured self-report and documented EHR data is important for assessing the validity of EHR-derived eligibility classification.[12,14]

Recent work has documented discordance between self-reported and EHR-derived smoking variables in primary care[12] and lung cancer screening clinic settings, including ethnic differences.[15,16] Most recently, Sabour and colleagues reported substantial discordance between EHR-documented and self-reported pack-year history in a single-institution study pooling two pilot trials (N=322), with moderate eligibility-classification agreement (Cohen’s kappa of 0.45) and approximately twofold higher adjusted odds of discordant eligibility among Hispanic patients.[16] The extent to which these findings generalize to larger pragmatic trial cohorts and to other minoritized groups, including Black patients, has not been systematically examined.

The objective of this study was to assess concordance between self-reported and EHR-documented pack-year history for lung cancer screening eligibility among adults aged 50 to 80 years with a smoking history who were screened for trial eligibility in a primary care-based pragmatic trial. We aimed to quantify agreement between data sources, estimate the proportion of participants who would be reclassified across the 20 pack-year eligibility threshold if discordance were present, and evaluate whether discordance and EHR documentation completeness varied by age, gender, and race.

## Methods

### Parent Study

Participants were drawn from the Precision Approaches to Lung Cancer Screening and Smoking Cessation Treatment in Primary Care (PRECISE) trial, a pragmatic clinical trial (NCT05627674) testing the impact of personalized risk feedback tools on uptake of primary and secondary lung cancer prevention interventions. PRECISE was approved by the Washington University in St. Louis School of Medicine Institutional Review Board (IRB ID #202203081). Trial staff collected participant self-report data through structured telephone screening using National Lung Screening Trial (NLST) criteria to assess pack-year history and lung cancer screening (LCS) eligibility.[3,17] This concordance analysis used trial screening data under the same IRB approval. This study is reported in accordance with the STROBE guidelines (completed checklist provided in Online Resource 1).[18]

### Study Design and Participants

We conducted a two-year retrospective cross-sectional analysis of adults aged 50 to 80 years with documented smoking history and English-language proficiency, screened for PRECISE between April 2023 and March 2025. Participants were eligible for analysis if they had both a self-reported pack-year value from PRECISE trial eligibility screening and EHR documentation of smoking history to derive a pack-year value. The EHR lookback window was unrestricted. Of 997 unique adults screened for PRECISE during this time frame, 753 met inclusion criteria. Exclusions (e.g., absence of EHR pack-year documentation interpretable at the 20 pack-year threshold, n=244) are shown in Fig. 1. All measures, conditions, and data exclusions relevant to this analysis are reported. The analytic sample was determined by including all unique adults screened for PRECISE between April 2023 and March 2025 who met inclusion criteria. No separate sample size calculation was performed for this secondary analysis.

**Fig. 1.**
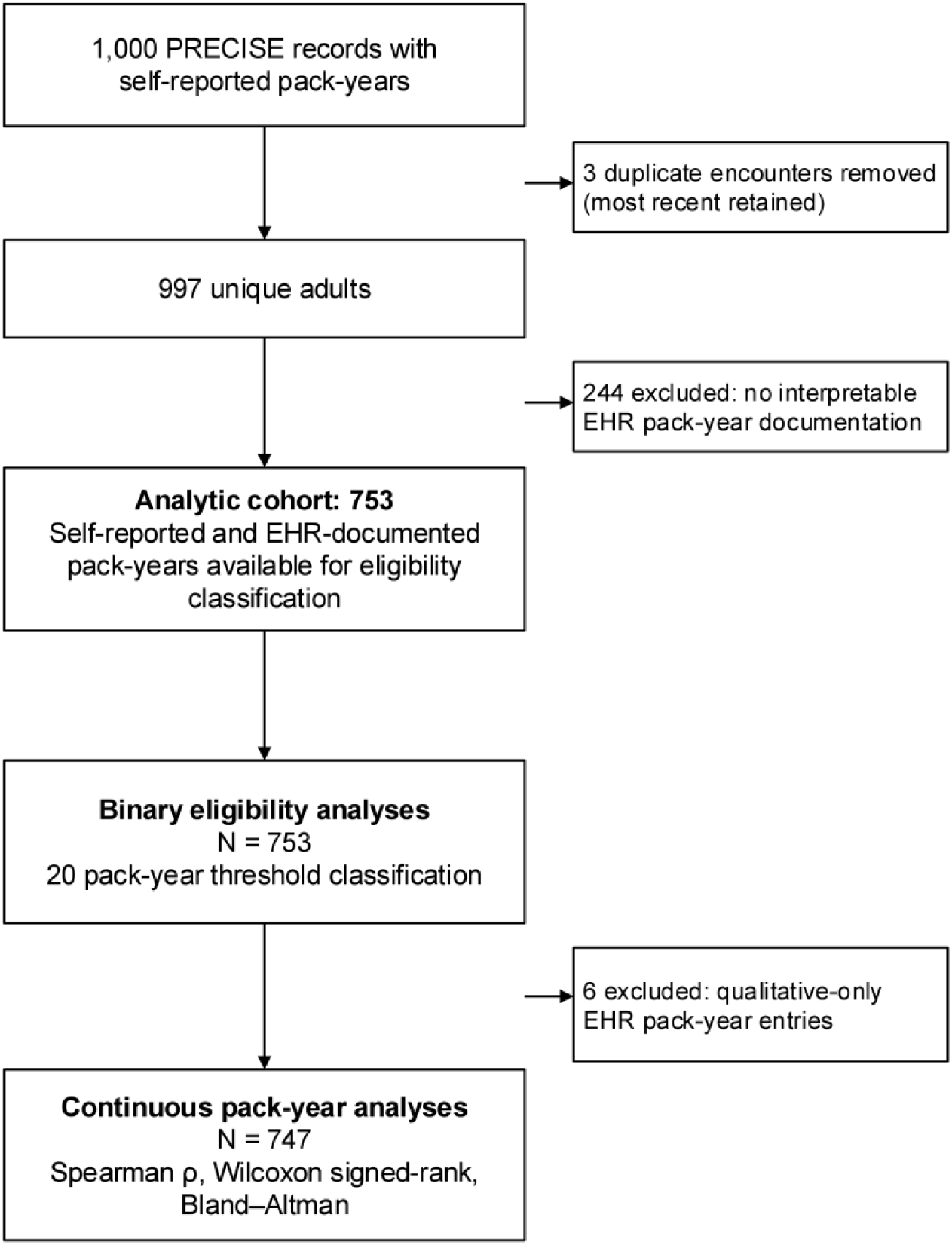
Participant flow diagram. Of 1,000 PRECISE records with self-reported pack-year data, 3 duplicate encounters were resolved by retaining the most recent record, yielding 997 unique adults. 244 participants were excluded for absence of EHR pack-year documentation interpretable at the 20 pack-year threshold, leaving 753 participants in the analytic cohort. Within the analytic cohort, the binary eligibility analyses (Cohen’s κ, McNemar’s test, percent agreement, reclassification rates) included all 753 participants, and the continuous pack-year analyses (Spearman’s ρ, Wilcoxon signed-rank, Bland–Altman) excluded 6 participants with qualitative-only EHR entries, yielding N = 747. EHR = electronic health record

### Self-Reported Pack-Year Ascertainment

Self-reported smoking history was collected using NLST criteria by trained research staff during trial eligibility screening.[3,17] Participants reported current and former smoking status, age at smoking initiation, packs per day, total years smoked, and, if applicable, age at quit. Pack-years were calculated as (packs per day) × (years smoked), summed across distinct smoking periods when participants reported variable intensity. The current and former pack-year fields were mutually exclusive across the analytic cohort, yielding complete classification of smoking status for all participants.

### EHR Pack-Year Ascertainment

Trained research staff abstracted each participant’s EHR smoking history data following a standardized abstraction manual. Abstractors reviewed structured social history fields and free-text clinical notes for the most recent available pack-year documentation, using specific search terms (Online Resource 2, S1). Values were recorded separately from primary care clinician (PCP) notes and from non-PCP clinical sources (e.g., specialty clinic notes, the structured smoking history tab, and social history fields). When values were available from both sources, the PCP-documented value was retained for primary analyses. Qualitative entries were classified according to prespecified rules (Online Resource 2, S2).

### Pack-Year Variable Construction

Pack-year values were operationalized in two ways to align analytic methods with available data. For continuous analyses (Spearman correlation, Wilcoxon signed-rank test, and Bland–Altman analysis), only numeric pack-year entries were used. For binary eligibility analyses (Cohen’s kappa, McNemar’s test, percent agreement, and reclassification rates), qualitative entries interpretable relative to the 20 pack-year threshold (e.g., “>25 PYs”) were retained. Coding rules and resulting cohort sizes are detailed in Online Resource 2, S2 and Fig. 1.

### Inter-Rater Reliability and Quality Assurance

As part of the EHR abstraction training and quality assurance process, an early subset of 30 participants (4% of the analytic cohort) was independently re-abstracted by a second trained research staff member blinded to the original abstraction. Continuous agreement was quantified using the intraclass correlation coefficient (two-way random effects, absolute agreement),[19] whereas binary eligibility agreement was quantified using Cohen’s kappa and percent agreement. Discrepancies were resolved by consensus review with the senior investigator, and the agreed-upon abstraction rules informed subsequent data abstraction.

### Demographic Variables

Participant demographic characteristics (age, gender, race, and ethnicity) were obtained from EHR structured fields. Race was self-reported in the EHR and categorized as Black, White, or Other. Race-stratified inferential analyses were limited to Black versus White participants. Ethnicity was categorized as Hispanic or Latino, non-Hispanic, or declined; ethnicity-stratified inferential analyses were not performed given small Hispanic subgroup size (n = 9). All 753 analytic participants had complete demographic data. Among the 244 participants in the non-analytic subcohort, 14 were missing demographic data and were excluded from logistic regression analyses of EHR documentation completeness.

### Outcomes

The primary outcome was concordance between self-reported and EHR-documented pack-years, assessed for the continuous pack-year value and the binary ≥20 pack-year LCS eligibility classification. Secondary outcomes included the proportion of participants reclassified across the eligibility threshold, variation in concordance by demographic subgroup, completeness of EHR pack-year documentation among all unique screened participants, and demographic predictors of missing EHR documentation and discordant eligibility classification. Exploratory outcomes included the direction of discordant classification and associations between documentation source and concordance.

### Statistical Analysis

Continuous pack-year values were summarized as medians with interquartile ranges; categorical variables as counts and percentages. Concordance was assessed using Spearman’s rank correlation with bootstrap 95% confidence intervals (1,000 replicates), the Wilcoxon signed-rank test for paired differences, and Bland–Altman analysis.[20] Binary eligibility agreement used Cohen’s kappa (with 95% confidence interval) and percent agreement, with McNemar’s test evaluating symmetry of discordant classifications. Reclassification was reported overall and by direction.

Prespecified subgroup analyses examined concordance stratified by age (50–59, 60–69, 70–80), gender, and race (Black versus White). Demographic predictors of two outcomes were evaluated using logistic regression: absence of EHR pack-year documentation among all unique screened participants with self-report data and discordant eligibility classification within the analytic cohort. Each model included age (continuous), gender, and race (Black versus White, White reference) as predictors. Results were reported as adjusted odds ratios with 95% confidence intervals. Subgroup analyses were interpreted as exploratory.

Three prespecified sensitivity analyses assessed robustness: restriction to PCP-source EHR documentation, exclusion of EHR values >100 pack-years, and exclusion of qualitative-only EHR entries. In a post-hoc sensitivity analysis, binary concordance was re-estimated after excluding participants whose EHR documentation date differed from the self-report screening date by more than two years.

Post-hoc exploratory analyses further characterized the observed racial difference in concordance, as each direction of discordant classification was modeled separately against concordant classification, and direction was modeled among discordant participants only. Discordance was additionally modeled with documentation source as a covariate. These analyses were not adjusted for multiplicity.

Missing data were not imputed; analyses used complete-case methodology, with proportion excluded reported. All tests were two-sided with α = 0.05. Analyses used R (version 4.5.2; R Foundation for Statistical Computing) with the dplyr, boot, irr, BlandAltmanLeh, psych, readxl, stringr, and ggplot2 packages. Claude Opus 4.8 (Anthropic) was used to assist with fixing and polishing portions of the R code for selected statistical and sensitivity analyses. All statistical methods and outputs were reviewed and verified by the authors.

## Results

### Cohort Characteristics

Between April 2023 and March 2025, 997 unique participants with self-reported pack-year data were identified after removal of 3 duplicate encounters (most recent encounter retained per participant). The analytic cohort comprised 753 participants with both self-reported pack-year data and EHR pack-year documentation interpretable at the 20 pack-year threshold (Fig. 1). Median age was 61 years (IQR 55–69; range 50–80), and 58.6% were female (n=441). Half identified as Black (380, 50.5%), 48.2% as White (363), and 1.3% as Other (10). Nine participants (1.2%) identified as Hispanic or Latino and 740 (98.3%) as non-Hispanic; 4 declined. Current smoking was reported by 301 (40.0%) and former smoking by 452 (60.0%). Median self-reported pack-years (N = 747) were 20.0 (IQR 10.0–33.0) and median EHR-documented pack-years (N = 747) were 15.0 (IQR 6.6–28.7). EHR documentation was derived from PCP notes for 319 participants (42.4%) and from non-PCP clinical sources for 434 (57.6%). Full participant characteristics are reported in Table 1.

**Table 1.** Participant Characteristics (N = 753)

| **Characteristic** | **Value** |
|---|---|
| **Age, years** |  |
| **Median (IQR)** | 61 (55–69) |
| **Range** | 50–80 |
| **50–59** | 324 (43.0) |
| **60–69** | 258 (34.3) |
| **70–80** | 171 (22.7) |
| **Gender, n (%)** |  |
| **Female** | 441 (58.6) |
| **Male** | 312 (41.4) |
| **Race, n (%)** |  |
| **Black** | 380 (50.5) |
| **White** | 363 (48.2) |
| **Other<sup>a</sup>** | 10 (1.3) |
| **Ethnicity, n (%)<sup>b</sup>** |  |
| **Hispanic or Latino** | 9 (1.2) |
| **Non-Hispanic** | 740 (98.3) |
| **Smoking status, n (%)** |  |
| **Current** | 301 (40.0) |
| **Former** | 452 (60.0) |
| **Self-reported pack-years<sup>c</sup>** |  |
| **Median (IQR)** | 20.0 (10.0–33.0) |
| **EHR-documented pack-years<sup>c</sup>** |  |
| **Median (IQR)** | 15.0 (6.6–28.7) |
| **EHR documentation source, n (%)** |  |
| **Primary care clinician note** | 319 (42.4) |
| **Non–primary care clinical source** | 434 (57.6) |

*Definition of abbreviations: EHR = electronic health record; IQR = interquartile range.*
<sup>a</sup> Other comprises participants who self-reported as Asian (n = 5), American Indian or Alaska Native (n = 1), Pacific Islander or Other (n = 1), biracial Black and White (n = 2), or who declined to report race (n = 1).
<sup>b</sup> Among 753 participants, 4 participants declined to report ethnicity.
<sup>c</sup> Restricted to participants with numeric values in both sources (N = 747).

### Continuous Concordance

Among 355 of 753 (47.1%) participants in the binary cohort with dates available in both sources, self-reported and EHR-documented pack-years differed by a median signed interval of –0.08 years (IQR –1.08 to +0.19), indicating that the two sources were largely time-matched. The two measures exhibited moderate rank-order agreement in the continuous cohort (N = 747; Spearman ρ = 0.63, 95% CI 0.58 to 0.68). The Wilcoxon signed-rank test indicated systematic differences between sources (V = 162,518, p < 0.001). Self-report exceeded EHR documentation in 433 participants (58.0%), EHR exceeded self-report in 276 (36.9%), and the two sources agreed exactly in 38 (5.1%). Bland–Altman analysis demonstrated a mean difference of +3.71 pack-years (95% CI 2.30 to 5.12), with self-report higher than EHR on average, and 95% limits of agreement ranging from −34.68 (95% CI −37.12 to −32.24) to +42.10 (95% CI 39.66 to 44.54) pack-years (Fig. 2). The mean difference did not vary systematically with the mean of paired pack-year values (Pearson r = −0.02, p = 0.59), indicating that the direction of disagreement between sources did not depend on a participant’s overall pack-year level, though the variability of differences was greater at higher values.

**Fig. 2.**
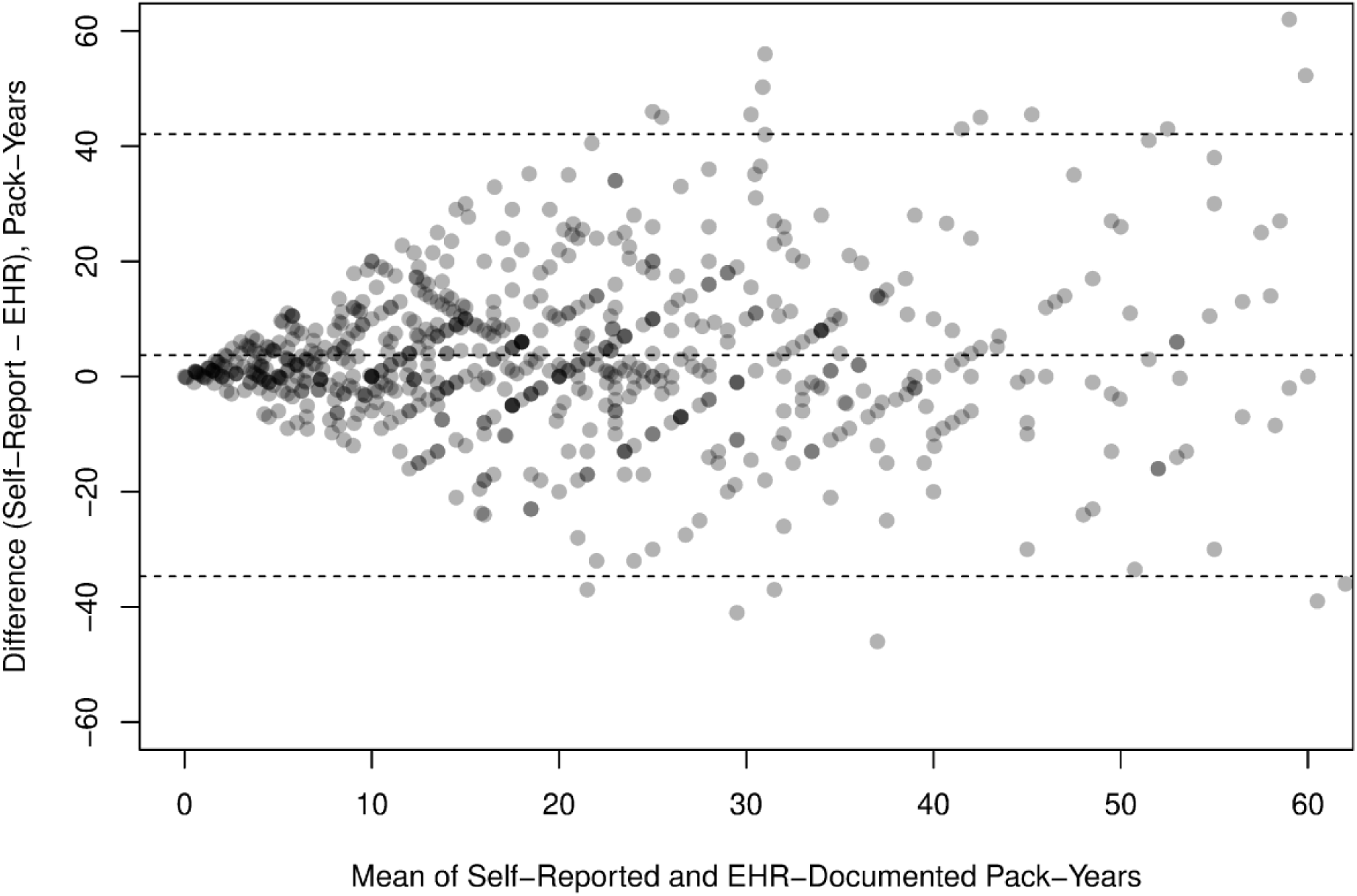
Bland–Altman plot of agreement between self-reported and EHR-documented pack-years (N = 747). The x-axis shows the mean of paired pack-year values; the y-axis shows the difference (self-report minus EHR). The central dashed horizontal line indicates the mean difference (+3.71 pack-years; 95% CI 2.30 to 5.12). The upper and lower dashed horizontal lines indicate the 95% limits of agreement (+42.10 pack-years, 95% CI 39.66 to 44.54; −34.68 pack-years, 95% CI −37.12 to −32.24). Self-report exceeded EHR documentation in 433 of 747 participants (58.0%). The mean difference did not vary systematically with the mean of paired values (Pearson r = −0.02, p = 0.59), but the magnitude of discordance was greater at higher mean pack-years. For clarity, axes are limited to the region containing 96% of observations (mean 0–60; difference ±60); 29 participants (3.9%) with values beyond these limits are not shown. All 747 contributed to the bias and limit-of-agreement estimates. EHR = electronic health record

### Eligibility Concordance and Reclassification

Agreement on binary ≥20 pack-year eligibility classification was moderate in the analytic cohort (N = 753; Cohen’s κ = 0.46, 95% CI 0.40 to 0.52; percent agreement 72.8%). McNemar’s test indicated asymmetric disagreement between sources (χ² = 19.98, df = 1, p < 0.001). Of 753 participants, 205 (27.2%) were reclassified across the 20 pack-year eligibility threshold depending on data source: 135 (17.9%) were classified as eligible by self-report but ineligible by EHR documentation, while 70 (9.3%) showed the reverse pattern (self-report ineligible, EHR eligible). The directional asymmetry favored self-report identification of screening-eligible patients, with self-report identifying 393 (52.2%) participants as eligible compared with 328 (43.6%) by EHR documentation (Table 2).

**Table 2.** Concordance Between Self-Reported and EHR-Documented Pack-Years (N = 753)

| *Eligibility classification cross-tabulation, n (%):* |  |  |  |
|  | **EHR eligible** | **EHR ineligible** | **Total (self-report)** |
|---|---|---|---|
| **Self-report eligible** | 258 (34.3) | 135 (17.9) | 393 (52.2) |
| **Self-report ineligible** | 70 (9.3) | 290 (38.5) | 360 (47.8) |
| **Total (EHR)** | 328 (43.6) | 425 (56.4) | 753 (100) |
| *Concordance metrics:* |  |  |  |
| **Measure** | **Subgroup** | **n** | **Value (95% CI)** |
| Cohen’s κ | All participants | 753 | 0.46 (0.40–0.52) |
| Percent agreement | All participants | 753 | 72.8% |
| McNemar’s test | All participants | 753 | χ<sup>2</sup> = 19.98, p < 0.001 |
| Reclassified across threshold | All participants | 753 | 205 (27.2%) |
| Cohen’s κ | Black | 380 | 0.28 (0.18–0.37) |
| Cohen’s κ | White | 363 | 0.63 (0.56–0.71) |
| Discordant eligibility (aOR)<sup>a</sup> | Black vs White | 743 | 2.34 (1.65–3.31), p < 0.001 |
| Absent EHR documentation (aOR)<sup>a</sup> | Black vs White | 971 | 0.77 (0.56–1.05), p = 0.10 |

*Definition of abbreviations: aOR = adjusted odds ratio; CI = confidence interval; EHR = electronic health record.*
<sup>a</sup> Models adjusted for age (continuous), gender, and race (Black versus White; White as reference).

### Inter-Rater Reliability

Among the 30-participant quality assurance subset re-abstracted by a second study staff member, agreement on the binary ≥20 pack-year classification was substantial (Cohen’s κ = 0.74, 95% CI 0.46 to 1.00; percent agreement 90.0%). Agreement on continuous pack-year values was moderate (intraclass correlation coefficient = 0.53, 95% CI 0.21 to 0.74; F = 3.21, p = 0.001). These estimates reflect the training stage rather than the finalized abstraction protocol.

### Subgroup and Sensitivity Analyses

In prespecified subgroup analyses, concordance varied substantially by race. Among Black participants, Cohen’s κ was 0.28 (35.8% discordant), compared with 0.63 among White participants (18.5% discordant). The directional asymmetry was more pronounced among Black participants, of whom 21.8% were classified as eligible by self-report but ineligible by EHR documentation (compared with 14.0% among White participants), and 13.9% showed the reverse pattern (compared with 4.4% among White participants). Concordant eligible classification was also less common among Black participants (25.5% vs 43.5%) (Fig. 3). In multivariable logistic regression adjusted for age and gender, Black participants had more than two times higher odds of discordant eligibility classification (adjusted odds ratio [aOR] 2.34, 95% CI 1.65 to 3.31, p < 0.001). In post-hoc analyses, Black participants were more likely to have EHR-eligible/self-report-ineligible discordance (aOR 4.11, 95% CI 2.25 to 7.50) than the reverse (aOR 1.80, 95% CI 1.20 to 2.69). Documentation source neither predicted nor attenuated discordance.

**Fig. 3.**
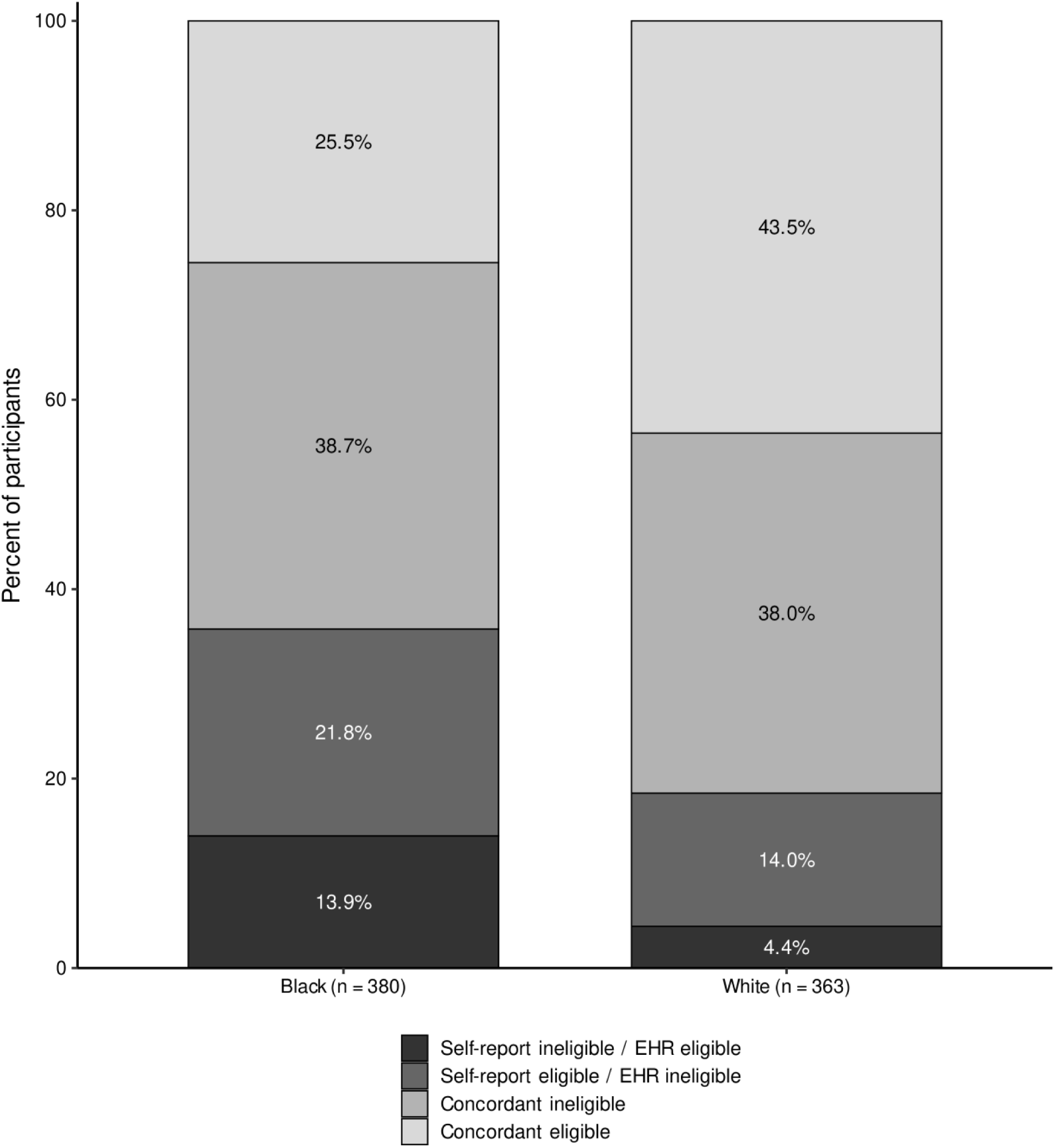
Eligibility classification by race. Stacked bars show the distribution of the four possible classification outcomes among Black (n = 380) and White (n = 363) participants: concordant eligible, concordant ineligible, self-report eligible / EHR ineligible, and self-report ineligible / EHR eligible. Discordant classification was more common among Black participants (35.8%) than White participants (18.5%), with the difference present in both directions. EHR = electronic health record

Concordance also varied modestly by age stratum (κ 0.39 in ages 50–59, 0.49 in 60–69, 0.53 in 70–80) and by gender (κ 0.49 in male, 0.43 in female) (Table 3). Among 971 screened participants with complete demographic data who identified as White or Black, the absence of EHR pack-year documentation was not significantly more likely among Black participants in multivariable analysis (aOR 0.77, 95% CI 0.56 to 1.05, p = 0.10).

**Table 3.** Subgroup and Sensitivity Analyses.

| **Analysis** | **Subgroup** | **n** | **Cohen’s κ (95% CI)** |
|---|---|---|---|
| Age, years | 50–59 | 324 | 0.39 (0.30–0.49) |
| Age, years | 60–69 | 258 | 0.49 (0.38–0.60) |
| Age, years | 70–80 | 171 | 0.53 (0.41–0.66) |
| Gender | Male | 312 | 0.49 (0.40–0.59) |
| Gender | Female | 441 | 0.43 (0.35–0.51) |
| PCP-source documentation only | All races | 319 | 0.47 (0.37–0.56) |
| PCP-source, race-stratified | Black | 178 | 0.29 (0.15–0.43) |
| PCP-source, race-stratified | White | 137 | 0.67 (0.55–0.80) |
| Excluding EHR values >100 pack-years | All races | 747 | 0.45 (0.39–0.52) |
| Excluding qualitative-only EHR entries | All races | 747 | 0.46 (0.40–0.53) |
| Excluding date gap >2 years | All races | 706 | 0.46 (0.40–0.52) |

*Definition of abbreviations: CI = confidence interval; EHR = electronic health record; PCP = primary care clinician.*

Three prespecified sensitivity analyses supported robustness of primary findings: concordance restricted to participants with PCP-source documentation (N = 319) yielded Cohen’s κ = 0.47 with 27.0% reclassification; exclusion of participants with EHR pack-year values >100 (N = 6 excluded) yielded κ = 0.45; and exclusion of participants with qualitative-only EHR entries (N = 6 excluded) yielded κ = 0.46. The race-stratified concordance disparity persisted in the PCP-source subcohort (κ 0.29 among Black participants vs 0.67 among White participants; Table 3). In post-hoc sensitivity analyses, we identified participants with documentation dates in both sources (n = 355) and re-estimated concordance after excluding the 47 whose dates differed by more than two years. Agreement was unchanged (N = 706; κ = 0.46, 27.2% reclassified).

## Discussion

In this pragmatic primary care trial cohort of 753 adults aged 50 to 80 with a smoking history, self-reported and EHR-documented pack-years showed only moderate concordance at the 20 pack-year lung cancer screening eligibility threshold. More than one in four participants (27.2%) were reclassified across the threshold depending on which data source determined eligibility. Self-report identified substantially more screening-eligible patients than EHR documentation (52.2% vs 43.6%). The disagreement was asymmetric, as self-report eligibility / EHR ineligibility (17.9%) occurred nearly twice as often as self-report ineligibility / EHR eligibility (9.3%). Concordance differed substantially by race, with Cohen’s κ of 0.28 among Black participants compared with 0.63 among White participants. In multivariable analysis, Black participants had more than twice the odds of discordant eligibility classification. These findings replicate and extend recent observations of EHR–self-report discordance in lung cancer screening eligibility ascertainment, and, to our knowledge, are the first in a large pragmatic-trial cohort to show that observed concordance differs meaningfully between Black and White patients.

Our findings extend a growing body of literature documenting discordance between self-reported and EHR-derived smoking variables in primary care and screening clinic populations. They replicate Sabour and colleagues, who reported substantial discordance in two pilot trials (N = 322; eligibility kappa = 0.45, ∼2-fold higher adjusted odds of discordant eligibility among Hispanic patients).[16] Our cohort was more than twice as large and observed nearly identical concordance (κ = 0.46) and 2-fold higher adjusted odds of discordance among Black patients (aOR 2.34). Whereas that cohort included few Black participants (4 of 321), our cohort, slightly over half of whom were Black, provides direct evidence of a concordance disparity. Together with the prior Hispanic finding, these results suggest that elevated discordance may extend across additional minoritized populations.

Earlier work in primary care by Patel and colleagues found that the EHR correctly identified only 35% of self-report-eligible patients, with 23% classified as ineligible and 41% having incomplete data; EHR pack-year documentation underestimated self-report in 74% of participants with both data sources.[12] Modin and colleagues reported 96% discordance between EHR pack-year history and a structured shared decision-making interview, with EHR underreporting pack-years in 85% of participants.[15] Our observed directional asymmetry (self-report > EHR in 58% of participants, identifying 20% more eligible patients) is consistent with these prior reports that EHR pack-year documentation systematically underrepresents cumulative tobacco exposure relative to structured patient interviews. Biological verification studies likewise support the validity of structured self-report, with discrepancies under 1.0% between face-to-face self-report and serum cotinine in nationally representative samples.[21]

Several mechanisms likely contribute to the observed discordance between self-report and EHR documentation. The most directly implicated is vendor-default pack-year calculation. Kukhareva and colleagues demonstrated that in an Epic-based academic health system, over 80% of patient records contained at least one data issue affecting baseline pack-year calculation: missing packs-per-day or years-smoked (43%), outdated data (25%), missing quit dates (17%), and recent changes in packs-per-day that retroactively revised cumulative pack-year estimates (17%).[13] A combined approach using most-recent and longitudinal smoking data identified 49% more potentially eligible patients than an approach relying on the most recent EHR entry.[13] Tarabichi and colleagues observed that downward revisions of EHR pack-year documentation from ≥30 to <10 pack-years across encounters were associated with a 34% reduction in the adjusted odds of LDCT ordering by primary care providers.[22] Fragmented documentation workflows compound these problems: implausible changes in EHR smoking status within a single year occur alongside encounter-level discrepancies when multiple provider roles contribute documentation.[23]

Our Bland–Altman analysis is consistent with this mechanistic picture: the mean difference between self-report and EHR was small and positive (+3.71 pack-years), with no proportional bias (Pearson r = −0.02, p = 0.59), but the magnitude of discordance was greater at higher mean exposures. One plausible explanation is that documentation gaps and retroactive recalculations accumulate with longer smoking histories, so larger bidirectional errors are produced with higher cumulative exposures. The race-stratified disparity in concordance, but not in completeness, is consistent with a disparity arising at the ascertainment step, not the availability step.

The race-stratified difference in concordance has substantive implications for screening equity. If we assume the structured patient interview (self-report) to be the gold standard of ascertaining a patient’s smoking pack-years, then relying on EHR pack-years for LCS would unnecessarily expose 13.9% self-report ineligible Black patients to the costs of LCS and deprive 21.8% self-report eligible Black patients of the clinical benefits of LCS (Fig. 3). Our finding adds a key layer to a well-established literature on LCS eligibility disparities. Aldrich and colleagues, in the Southern Community Cohort Study of 48,364 ever-smokers, found that only 32% of Black smokers diagnosed with lung cancer would have qualified for USPSTF screening compared with 56% of White smokers, primarily because Black smokers accumulated fewer pack-years.[24] Pinheiro and colleagues found that, even after the 2021 USPSTF age and pack-year revisions, only 28.8% of Black participants met LCS eligibility criteria compared with 34.6% of White participants, with an adjusted eligibility gap of 12.2 percentage points that persisted after accounting for socioeconomic factors and residential segregation.[25] In a secondary analysis of the National Lung Screening Trial, Tanner and colleagues found that Black participants screened with LDCT derived a larger point-estimate mortality reduction than White participants (hazard ratio 0.61 versus 0.86), underscoring the clinical stakes of correct identification.[26] Potter and colleagues separately reported that substituting a 20-year smoking-duration cutoff for the 20 pack-year cutoff eliminated the eligibility disparity between Black and White individuals.[14] Our findings add a concordance disparity distinct from these eligibility-criterion disparities: even when a patient’s smoking history is documented in the EHR, Black patients face substantially higher odds of being discordantly classified across the eligibility threshold. Our prespecified analysis of EHR pack-year documentation completeness was null (aOR 0.77, 95% CI 0.56 to 1.05, p = 0.10), suggesting the equity gap arises in concordance rather than availability. This pattern is consistent with a broader literature on racial bias in clinical data systems, in which proxies that appear neutral can systematically produce disparate outcomes for minoritized patients. For example, a widely deployed risk-stratification algorithm using costs as a proxy for need underestimated illness in Black patients; a counterfactual simulation increased identification for additional care from 17.7% to 46.5%.[27] Hybrid workflows incorporating both forms of documentation should be evaluated as a candidate approach to mitigate the concordance gap at the eligibility-identification step. However, although documentation source did not account for the difference, the underlying mechanisms driving race-stratified differences cannot be fully adjudicated by this study and warrant targeted investigation.

To our knowledge, this is the largest pragmatic primary care trial cohort in which EHR-versus-self-report pack-year concordance has been systematically evaluated. The prespecified plan included race-stratified subgroup analyses and three sensitivity analyses, with post-hoc date-gap and exploratory analyses, supporting robustness. Inter-rater reliability was substantial for binary eligibility classification (κ = 0.74).

Limitations include data collection at a single academic medical center and a single EHR vendor (Epic), which may limit generalizability. The Hispanic subgroup was too small (n = 9) to support inferential analyses, so we could not assess whether Sabour and colleagues’ specific findings with this ethnicity generalize to our setting.[16] Documentation dates were available for both sources in 47.1% of the analytic cohort, so misalignment could not be excluded for the remainder. Our cross-sectional design cannot establish the mechanism of the race-stratified concordance disparity. Finally, although biological-verification studies support self-report validity, we cannot rule out that some portion of the observed discordance reflects self-report error.[21]

Future work should pursue multi-site replication across diverse EHR vendors, qualitative research on the documentation practices underlying the race-stratified concordance gap, and implementation studies of hybrid self-report-plus-EHR workflows incorporating longitudinal-data approaches and natural language processing.[13] Whether the concordance gap translates into downstream disparities in LCS uptake and outcomes remains a key open question.

## Conclusion

In a pragmatic primary care cohort of 753 adults assessed for lung cancer screening eligibility, self-reported and EHR-documented pack-year history showed only moderate concordance, with 27.2% of participants reclassified across the 20 pack-year eligibility threshold. Discordance was more than twice as common among Black patients as among White patients, identifying a concordance disparity distinct from established eligibility-criterion disparities. Hybrid workflows combining structured self-report with EHR documentation should be evaluated as a mitigation strategy.

## Supporting information

Online Resource 1 and 2

## Statements and Declarations

### Data Availability

The de-identified analytic dataset supporting the concordance analyses will be available in the Dryad Digital Repository upon publication. Participant-level source data cannot be shared publicly because they contain protected health information and are restricted under the Washington University in St. Louis School of Medicine Institutional Review Board approval (IRB ID #202203081).

### Compliance with Ethical Standards

The PRECISE trial was approved by the Washington University in St. Louis School of Medicine Institutional Review Board (IRB ID #202203081), and all participants provided informed consent. This concordance analysis was conducted under the same approval. All procedures were performed in accordance with the Declaration of Helsinki.

### Trial Registration

ClinicalTrials.gov NCT05627674, registered 28 November 2022.

## Acknowledgements

We acknowledge the efforts of the interviewers for the MOTIVATE and PRECISE studies. Their assistance with data collection in these trials made this study possible.

## Author Contributions

Kanishk Satish (Data curation, Formal analysis, Visualization, Writing – original draft, Writing – review & editing); Thue Rammaha (Writing – original draft, Writing – review & editing); Patricia Salyer (Data curation, Project administration, Supervision, Writing – review & editing); Albina Hashmi (Data curation, Writing – original draft, Writing – review & editing); Christopher Jung (Data curation, Writing – review & editing); Ali Lateef (Project administration, Supervision, Writing – review & editing); Audrey Aton (Project administration, Supervision, Writing – review & editing); Nina Smock (Project administration, Supervision, Writing – review & editing); Benjamin L. Hoemann (Writing – review & editing); Michelle I. Silver (Writing – review & editing); Li-Shiun Chen (Funding acquisition, Investigation, Methodology, Writing – review & editing); Alex T. Ramsey (Conceptualization, Formal analysis, Funding acquisition, Investigation, Methodology, Supervision, Writing – original draft, Writing – review & editing).

## References

1. Siegel, R. L., Giaquinto, A. N., & Jemal, A. (2024). Cancer statistics, 2024. CA: A Cancer Journal for Clinicians, 74(1), 12–49. 10.3322/caac.21820

2. Dela Cruz, C. S., Tanoue, L. T., & Matthay, R. A. (2011). Lung cancer: Epidemiology, etiology, and prevention. Clinics in Chest Medicine, 32(4), 605–644. 10.1016/j.ccm.2011.09.001

3. National Lung Screening Trial Research Team, Aberle, D. R., Adams, A. M., et al. (2011). Reduced lung-cancer mortality with low-dose computed tomographic screening. The New England Journal of Medicine, 365(5), 395–409. 10.1056/NEJMoa1102873

4. de Koning, H. J., van der Aalst, C. M., de Jong, P. A., et al. (2020). Reduced lung-cancer mortality with volume CT screening in a randomized trial. The New England Journal of Medicine, 382(6), 503–513. 10.1056/NEJMoa1911793

5. US Preventive Services Task Force, Krist, A. H., Davidson, K. W., et al. (2021). Screening for lung cancer: US Preventive Services Task Force recommendation statement. JAMA, 325(10), 962–970. 10.1001/jama.2021.1117

6. Wolf, A. M. D., Oeffinger, K. C., Shih, T. Y., et al. (2024). Screening for lung cancer: 2023 guideline update from the American Cancer Society. CA: A Cancer Journal for Clinicians, 74(1), 50–81. 10.3322/caac.21811

7. Jonas, D. E., Reuland, D. S., Reddy, S. M., et al. (2021). Screening for lung cancer with low-dose computed tomography: Updated evidence report and systematic review for the US Preventive Services Task Force. JAMA, 325(10), 971–987. 10.1001/jama.2021.0377

8. Henderson, L. M., Su, I. H., Rivera, M. P., et al. (2024). Prevalence of lung cancer screening in the US, 2022. JAMA Network Open, 7(3), e243190. 10.1001/jamanetworkopen.2024.3190

9. Bandi, P., Star, J., Ashad-Bishop, K., et al. (2024). Lung cancer screening in the US, 2022. JAMA Internal Medicine, 184(8), 882–891. 10.1001/jamainternmed.2024.1655

10. Lewis, J. A., Petty, W. J., Tooze, J. A., et al. (2015). Low-dose CT lung cancer screening practices and attitudes among primary care providers at an academic medical center. *Cancer Epidemiology*, Biomarkers & Prevention, 24(4), 664–670. 10.1158/1055-9965.EPI-14-1241

11. Brigham, J., Lessov-Schlaggar, C. N., Javitz, H. S., et al. (2010). Validity of recall of tobacco use in two prospective cohorts. American Journal of Epidemiology, 172(7), 828–835. 10.1093/aje/kwq179

12. Patel, N., Miller, D. P., Jr., Snavely, A. C., et al. (2020). A comparison of smoking history in the electronic health record with self-report. American Journal of Preventive Medicine, 58(4), 591–595. 10.1016/j.amepre.2019.10.020

13. Kukhareva, P. V., Caverly, T. J., Li, H., et al. (2022). Inaccuracies in electronic health records smoking data and a potential approach to address resulting underestimation in determining lung cancer screening eligibility. Journal of the American Medical Informatics Association, 29(5), 779–788. 10.1093/jamia/ocac020

14. Potter, A. L., Xu, N. N., Senthil, P., et al. (2024). Pack-year smoking history: An inadequate and biased measure to determine lung cancer screening eligibility. Journal of Clinical Oncology, 42(17), 2026–2037. 10.1200/JCO.23.01780

15. Modin, H. E., Fathi, J. T., Gilbert, C. R., et al. (2017). Pack-year cigarette smoking history for determination of lung cancer screening eligibility: Comparison of the electronic medical record versus a shared decision-making conversation. Annals of the American Thoracic Society, 14(8), 1320–1325. 10.1513/AnnalsATS.201612-984OC

16. Sabour, R., Bharucha, M., Gandhi, R., et al. (2025). Reliability of electronic medical record to assess patient’s eligibility for lung cancer screening: Analysis of two pilot trials. Journal of the American College of Radiology, 22(12), 1500–1509. 10.1016/j.jacr.2025.10.020

17. National Lung Screening Trial Research Team, Aberle, D. R., Adams, A. M., et al. (2010). Baseline characteristics of participants in the randomized National Lung Screening Trial. Journal of the National Cancer Institute, 102(23), 1771–1779. 10.1093/jnci/djq434

18. von Elm, E., Altman, D. G., Egger, M., et al. (2007). The Strengthening the Reporting of Observational Studies in Epidemiology (STROBE) statement: Guidelines for reporting observational studies. Annals of Internal Medicine, 147(8), 573–577. 10.7326/0003-4819-147-8-200710160-00010

19. Koo, T. K., & Li, M. Y. (2016). A guideline of selecting and reporting intraclass correlation coefficients for reliability research. Journal of Chiropractic Medicine, 15(2), 155–163. 10.1016/j.jcm.2016.02.012

20. Bland, J. M., & Altman, D. G. (1986). Statistical methods for assessing agreement between two methods of clinical measurement. The Lancet, 327(8476), 307–310. 10.1016/S0140-6736(86)90837-8

21. Yeager, D. S., & Krosnick, J. A. (2010). The validity of self-reported nicotine product use in the 2001–2008 National Health and Nutrition Examination Survey. Medical Care, 48(12), 1128–1132. 10.1097/MLR.0b013e3181ef9948

22. Tarabichi, Y., Kats, D. J., Kaelber, D. C., et al. (2018). The impact of fluctuations in pack-year smoking history in the electronic health record on lung cancer screening practices. Chest, 153(2), 575–578. 10.1016/j.chest.2017.10.040

23. Polubriaginof, F., Salmasian, H., Albert, D. A., et al. (2018). Challenges with collecting smoking status in electronic health records. AMIA Annual Symposium Proceedings, 2017, 1392– 1400. https://pmc.ncbi.nlm.nih.gov/articles/PMC5977725/

24. Aldrich, M. C., Mercaldo, S. F., Sandler, K. L., et al. (2019). Evaluation of USPSTF lung cancer screening guidelines among African American adult smokers. JAMA Oncology, 5(9), 1318–1324. 10.1001/jamaoncol.2019.1402

25. Pinheiro, L. C., Groner, L., Soroka, O., et al. (2022). Analysis of eligibility for lung cancer screening by race after 2021 changes to US Preventive Services Task Force screening guidelines. JAMA Network Open, 5(9), e2229741. 10.1001/jamanetworkopen.2022.29741

26. Tanner, N. T., Gebregziabher, M., Hughes Halbert, C., et al. (2015). Racial differences in outcomes within the National Lung Screening Trial: Implications for widespread implementation. American Journal of Respiratory and Critical Care Medicine, 192(2), 200–208. 10.1164/rccm.201502-0259OC

27. Obermeyer, Z., Powers, B., Vogeli, C., et al. (2019). Dissecting racial bias in an algorithm used to manage the health of populations. Science, 366(6464), 447–453. 10.1126/science.aax2342

