## Supplementary material for "Concordance Between Self-Reported and Electronic Health Record-Documented Smoking History for Lung Cancer Screening Eligibility": Online Resource 1 and 2

### STROBE Statement—checklist of items that should be included in reports of observational studies

| | Item No. | Recommendation | Page No. | Relevant text from manuscript |
|---|---|---|---|---|
| **Title and abstract** | 1 | (*a*) Indicate the study’s design with a commonly used term in the title or the abstract | 1 | “We conducted a cross-sectional analysis of adults aged 50–80” (Abstract, Methods) |
| | | (*b*) Provide in the abstract an informative and balanced summary of what was done and what was found | 1–2 | Structured abstract (Introduction, Methods, Results, Conclusions) reporting cohort size, primary concordance, race-stratified findings, and conclusion. |
| **Introduction** | | | | |
| Background/rationale | 2 | Explain the scientific background and rationale for the investigation being reported | 5–6 | The Introduction establishes LDCT screening and the ≥20 pack-year threshold, including consequences of misclassification, limitations of self-report and EHR documentation, and prior discordance work motivating the study (Sabour, Patel, Modin). |
| Objectives | 3 | State specific objectives, including any prespecified hypotheses | 6 | The objective of the study is to assess concordance between self-reported and EHR-documented pack-year history. Three specific aims: agreement between data sources, |

| | | | | |
|---|---|---|---|---|
| | | | | reclassification proportion, and whether discordance/completeness varied by age, gender, and race. |
| **Methods** | | | | |
| Study design | 4 | Present key elements of study design early in the paper | 1,7 | "We conducted a two-year retrospective cross-sectional analysis of adults aged 50 to 80…" (Methods, Study Design and Participants). |
| Setting | 5 | Describe the setting, locations, and relevant dates, including periods of recruitment, exposure, follow-up, and data collection | 7 | PRECISE trial (NCT05627674), Washington University in St. Louis; IRB ID 202203081; participants screened between April 2023 and March 2025. The EHR lookback window was unrestricted. |
| Participants | 6 | (*a*) *Cohort study*—Give the eligibility criteria, and the sources and methods of selection of participants. Describe methods of follow-up<br>*Case-control study*—Give the eligibility criteria, and the sources and methods of case ascertainment and control selection. Give the rationale for the choice of cases and controls<br>*Cross-sectional study*—Give the eligibility criteria, and the sources and methods of selection of participants | 7, 29 | Adults 50–80 with documented smoking history and English-language proficiency, screened for PRECISE, eligible if they had both a self-reported pack-year value and EHR pack-year documentation interpretable at the 20 pack-year threshold. 997 screened, 753 included (Figure 1). Follow-up: not applicable as single-timepoint concordance analysis. |
| | | (*b*) *Cohort study*—For matched studies, give matching criteria and number of exposed and unexposed | N/A | N/A |

| | | | | |
|---|---|---|---|---|
| | | *Case-control study*—For matched studies, give matching criteria and the number of controls per case | | |
| Variables | 7 | Clearly define all outcomes, exposures, predictors, potential confounders, and effect modifiers. Give diagnostic criteria, if applicable | 8, 9 | Primary outcome: concordance between self-reported and EHR-documented pack-years (continuous value and binary ≥20 pack-year eligibility). Secondary outcomes: reclassification proportion, subgroup variation, EHR documentation completeness, and demographic predictors of missing documentation and discordant eligibility. Exploratory outcomes: direction of discordant classification and associations between documentation source and concordance. Regression predictors: race (Black vs White), with age (continuous) and gender as covariates. |
| Data sources/ measurement | 8* | For each variable of interest, give sources of data and details of methods of assessment (measurement). Describe comparability of assessment methods if there is more than one group | 7,8 | Self-reported pack-years collected via structured NLST-criteria telephone screening. EHR pack-years abstracted by trained staff from structured social-history fields and clinical notes using a written manual |

| | | | | |
|---|---|---|---|---|
| | | | | and pre-specified search terms (see Online Resource 2, S1). We prioritized PCP-source and set pre-specified rules for qualitative entries. Two sources (self-report vs EHR) compared by identical pack-year definition. |
| Bias | 9 | Describe any efforts to address potential sources of bias | 9–11 | Measurement bias addressed by blinded re-abstraction of 30 participants (IRR). Robustness to source, outlier, qualitative-coding, and documentation-timing addressed by sensitivity analyses. Missingness addressed by complete-case analysis with proportion excluded reported and a logistic model of EHR documentation completeness. |
| Study size | 10 | Explain how the study size was arrived at | 7 | Sample comprised unique adults screened for PRECISE from April 2023 to March 2025 who met inclusion criteria (997 screened to 753 analytic). The analysis used all available eligible participants from the parent trial. |

Continued on next page

| | | | | |
|---|---|---|---|---|
| Quantitative variables | 11 | Explain how quantitative variables were handled in the analyses. If applicable, describe which groupings were chosen and why | 8–10 | Pack years were operationalized two ways: continuous for Spearman, Wilcoxon, and Bland-Altman. Binary ≥20 pack-year eligibility (retaining interpretable qualitative entries) for kappa, McNemar, percent agreement, and reclassification. Age analysed continuously (regression) and in strata (50–59, 60–69, 70–80). Race grouped as Black vs White for inferential analyses. |
| Statistical methods | 12 | (*a*) Describe all statistical methods, including those used to control for confounding | 10 | Spearman rank correlation with bootstrap 95% CIs (1,000 replicates), Wilcoxon signed-rank, Bland-Altman, Cohen's kappa with 95% CI, percent agreement, and McNemar's test. Multivariable logistic regression adjusted for age, gender, and race. |
| | | (*b*) Describe any methods used to examine subgroups and interactions | 10 | Pre-specified subgroup analyses stratified by age, gender, and race (Black vs White). |
| | | (*c*) Explain how missing data were addressed | 11 | Not imputed; complete-case methodology used, with proportion excluded reported. |
| | | (*d*) *Cohort study*—If applicable, explain how loss to follow-up was addressed<br>*Case-control study*—If applicable, explain how matching of cases and controls was addressed<br>*Cross-sectional study*—If applicable, describe analytical methods taking account of sampling strategy | N/A | N/A – Single-timepoint concordance analysis |

| | | | | |
|---|---|---|---|---|
| | | (*e*) Describe any sensitivity analyses | 10 | Three pre-specified (PCP-source restriction, exclusion of EHR values >100 pack-years, exclusion of qualitative-only entries) and one post-hoc (exclusion of documentation dates differing by >2 years). |
| **Results** | | | | |
| Participants | 13* | (a) Report numbers of individuals at each stage of study—eg numbers potentially eligible, examined for eligibility, confirmed eligible, included in the study, completing follow-up, and analysed | 11,29 | 997 unique adults screened; 753 met inclusion criteria; 753 in binary and 747 in continuous analyses (Figure 1). |
| | | (b) Give reasons for non-participation at each stage | 7,11,29 | 244 excluded for absence of EHR pack-year documentation; 3 duplicate encounters removed; 6 qualitative-only entries excluded from continuous analyses (Figure 1). |
| | | (c) Consider use of a flow diagram | 29 | See Figure 1 (participant flow diagram) |
| Descriptive data | 14* | (a) Give characteristics of study participants (eg demographic, clinical, social) and information on exposures and potential confounders | 11,12,24,25 | Median age, gender, race, ethnicity, smoking status, pack-year medians, and EHR documentation source reported in text and Table 1. |
| | | (b) Indicate number of participants with missing data for each variable of interest | 9,11 | All 753 analytic participants had complete demographic data; of the 244 non-analytic participants, 14 with missing demographic data were excluded from the completeness regression. |
| | | (c) *Cohort study*—Summarise follow-up time (eg, average and total amount) | N/A | No follow-up time. |

| | | | | |
|---|---|---|---|---|
| Outcome data | 15* | *Cohort study*—Report numbers of outcome events or summary measures over time | N/A | *N/A* |
| | | *Case-control study*—Report numbers in each exposure category, or summary measures of exposure | N/A | *N/A* |
| | | *Cross-sectional study*—Report numbers of outcome events or summary measures | 12,13,26 | *Concordance summary measures: Spearman $\rho$, Cohen's $\kappa$, percent agreement, reclassification counts, Bland-Altman, and the eligibility cross-tabulation (Table 2).* |
| Main results | 16 | (*a*) Give unadjusted estimates and, if applicable, confounder-adjusted estimates and their precision (eg, 95% confidence interval). Make clear which confounders were adjusted for and why they were included | 13,14,26,27 | Unadjusted subgroup kappas reported; adjusted odds ratios with 95% CIs for discordant eligibility (aOR 2.34) and absent documentation (aOR 0.77), adjusted for age, gender, and race. |
| | | (*b*) Report category boundaries when continuous variables were categorized | 5,10 | Age strata (50–59, 60–69, 70–80) and the 20 pack-year eligibility threshold defined. |
| | | (*c*) If relevant, consider translating estimates of relative risk into absolute risk for a meaningful time period | 12 | Not applicable: reclassification already reported in absolute terms (205 [27.2%]); odds ratios not translated to absolute risk. |

Continued on next page

| | | | | |
|---|---|---|---|---|
| Other analyses | 17 | Report other analyses done—eg analyses of subgroups and interactions, and sensitivity analyses | 13,14,28 | Subgroup analyses by age, gender, and race, and four sensitivity analyses, reported. Post-hoc exploratory analyses modelling direction of discordance separately and discordance with documentation source as a covariate. |
| **Discussion** | | | | |
| Key results | 18 | Summarise key results with reference to study objectives | 14,15 | Key results summarized with reference to objectives: moderate concordance, 27.2% reclassification, and the race-stratified concordance disparity. |
| Limitations | 19 | Discuss limitations of the study, taking into account sources of potential bias or imprecision. Discuss both direction and magnitude of any potential bias | 18 | Single-center/single-vendor (Epic) limitation, small Hispanic subgroup, cross-sectional design, and possible residual self-report error. |
| Interpretation | 20 | Give a cautious overall interpretation of results considering objectives, limitations, multiplicity of analyses, results from similar studies, and other relevant evidence | 14–18 | Cautious interpretation integrating the mechanistic literature, equity implications, comparison with prior studies, and statements that the mechanism cannot be adjudicated by this design. Post-hoc analyses not adjusted for multiplicity. |
| Generalisability | 21 | Discuss the generalisability (external validity) of the study results | 18 | Single-site, single-EHR-vendor data noted as limiting generalizability, with a call for multi-site, multi-vendor replication. |
| **Other information** | | | | |

| | | | | |
|---|---|---|---|---|
| Funding | 22 | Give the source of funding and the role of the funders for the present study and, if applicable, for the original study on which the present article is based | 2–3 | NIH (NCI, NIDA, NCATS), DoD, and the Taylor Family Institute funding listed, with a statement that funders had no role in design, data collection, analysis, or reporting |

*Give information separately for cases and controls in case-control studies and, if applicable, for exposed and unexposed groups in cohort and cross-sectional studies.

**Note:** An Explanation and Elaboration article discusses each checklist item and gives methodological background and published examples of transparent reporting. The STROBE checklist is best used in conjunction with this article (freely available on the Web sites of PLoS Medicine at http://www.plosmedicine.org/, Annals of Internal Medicine at http://www.annals.org/, and Epidemiology at http://www.epidem.com/). Information on the STROBE Initiative is available at www.strobe-statement.org.

### Online Resource 2

#### Supplementary Content

##### S1. EHR Abstraction Search Terms

Abstractors searched structured social history fields and free-text clinical notes for the following terms: “smoking”, “smoke”, “tobacco”, “pack”, “ppd”, and “pack years”. When the EHR recorded individual smoking components (packs per day and years smoked) but no computed total, pack-years were calculated as packs per day × years smoked.

##### S2. Qualitative EHR Entry Coding

All non-numeric EHR pack-year entries (n=10 across both source columns) were classified by a prespecified rule set:

1. Entries unambiguously above the 20 pack-year threshold (e.g., “>25”, “>30”) were classified as eligible.
2. Entries unambiguously below the threshold (e.g., “<20”, “~1”, “6 to 7”) were classified as ineligible.
3. Entries that straddled the threshold (e.g., “16.5+”, where the patient may or may not have crossed 20 pack-years) were treated as missing for binary eligibility.
4. Qualitative descriptors without quantitative or directional information (e.g., “heavy smoker”) were treated as missing in both analyses.

Three participants with a qualitative entry in one source column had a numeric value in the alternate source and were retained in continuous analyses. These rules yielded a binary cohort of N=753 and a continuous cohort of N=747 (Fig. 1).
